# A multi-population GWAS resolves the temporal, cellular, and trait-specific architecture of COPD risk

**DOI:** 10.64898/2026.12.15.26370045

**Authors:** Andrew M. Pregnall, Joseph D. Planer, Michael P. Morley, James Tsaggaris, Shuai Yuan, Will Jackson, Stephany Perez Rojas, Ivy Cao, Andrew R. Peterson, Edward E. Morrisey, Jeremy Katzen, David B. Frank, Michael G. Levin, Daniel P. Kelly, Benjamin F. Voight, Maria C. Basil, Scott M. Damrauer

## Abstract

Chronic obstructive pulmonary disease (COPD) encompasses heterogeneous clinical phenotypes that arise from the interactions between environmental exposures and biological processes across diverse lung cell populations at different stages of life. How inherited susceptibility connects these pathologies to the cell types and stages of life in which they arise remains poorly resolved. We integrated a multi-population genome-wide association meta-analysis of 221,444 individuals with and 1,954,486 individuals without clinically diagnosed COPD with single-cell profiles of lung development, adult health, and COPD to resolve this complexity along trait, cellular, and temporal axes. We identified 184 associated loci and prioritized 179 candidate effector genes. Multi-trait analyses distinguished genetic overlap with smoking behavior and spirometric lung function from susceptibility unexplained by these traits. Prioritized genes mapped to epithelial, endothelial, mesenchymal, and immune populations, implicating multiple cellular processes within the shared clinical diagnosis. Among prioritized genes expressed in the lung, 27% were differentially expressed in adult COPD and 52% exhibited dynamic expression over postnatal development. Thirty-one transcription factor regulons were enriched for prioritized genes, with several exhibiting increased expression in adult disease. Together, these findings support a model in which COPD susceptibility spans programs involved in building, maintaining, and repairing the lung, connecting trait-related genetic variation to the cellular and temporal contexts in which distinct mechanisms converge on disease.

## Introduction

Chronic obstructive pulmonary disease (COPD) is a leading cause of morbidity and mortality worldwide, encompassing heterogeneous combinations of airflow obstruction, airway inflammation, mucus hypersecretion, and alveolar destruction [1–3]. These abnormalities can arise through independent biological processes, with the clinical diagnosis reflecting a convergence of multiple mechanisms of pathology [3–5]. Genetic studies provide an opportunity to investigate this heterogeneity by identifying heritable factors that contribute to the diagnosis. Although genome-wide association studies have identified numerous COPD-associated loci, the processes through which candidate effector genes contribute to disease remain incompletely understood [5–9]. This challenge is particularly significant in the lung, where more than 40 cell types perform distinct but interacting functions in gas exchange, airway clearance, tissue support, and host defense [10]. Susceptibility arising through impaired tissue protection, altered immune responses, or abnormal lung development may therefore converge on a similar set of symptoms and physiological impairments. Connecting genetic associations to these cellular functions is essential to understanding the biological heterogeneity encompassed within clinically defined COPD.

Although COPD manifests in adulthood, its pathogenesis is hypothesized to at least partially originate during lung development [11]. Longitudinal studies have demonstrated that COPD can arise from low lung function attainment in early adulthood as well as from accelerated subsequent decline [12, 13]. Prior studies have reinforced this hypothesis by implicating genes and regulatory elements that are active during fetal development [5, 6] but have not yielded a cell-type-resolved understanding of how COPD-associated genes participate in human postnatal lung maturation or how those programs relate to established disease. A systematic understanding of COPD therefore requires determining where and when candidate genes are expressed, and assessing how their expression changes in disease. This framework connects the developmental origins of impaired lung function with the diversity of mechanisms operating in established disease.

Here, we perform a multi-population GWAS meta-analysis of 221,444 individuals with and 1,954,486 individuals without clinically diagnosed COPD and integrate this with single-cell profiles of postnatal lung development, healthy adult lung, and COPD [14]. We first quantify the genetic overlap of COPD with smoking behavior and spirometric lung function at genome-wide and locus-specific scales. We then prioritize candidate effector genes and map their expression across lung cell populations, developmental trajectories, and adult disease states. Finally, we examine regulatory networks enriched for COPD-prioritized genes to identify candidate regulators linking developmental programs with disease-associated expression. Together, these analyses decompose COPD along complementary trait, cellular, and temporal axes, providing a framework for investigating how distinct biological processes converge on a heterogeneous clinical disease.

## Results

### Genetic discovery for COPD

We conducted a multi-population GWAS meta-analysis using a fixed-effects, inverse-variance weighted approach to combine summary statistics for clinically diagnosed COPD from the All of Us Research Program [15], VA Million Veteran Program [7], Genes and Health [16], and the Global Biobank Meta-Analysis Initiative [8] (Fig. 1a; Supplementary Table 1). The meta-analysis comprised 221,444 people with and 1,954,486 people without clinically diagnosed COPD yielding an effective sample size of 743,944 individuals. Compared to the most recent largest GWAS of spirometrically defined COPD [6] and the most recent largest GWAS of clinically defined COPD [8], this represents a 6-fold and 2.4-fold increase in effective sample size with 26% of our effective sample size comprised of individuals most genetically similar to non-European reference populations (Fig. 1b) [17]. In total, we identified 184 independent COPD risk loci (Fig. 1c,d; Extended Data Fig. 1; Supplementary Tables 2 and 3), including 78 that have not previously been reported to associate with COPD in the Open Targets Platform v26.06 (https://platform.opentargets.org/) or underlying summary statistics that contributed to the meta-analysis.

**Fig. 1.**
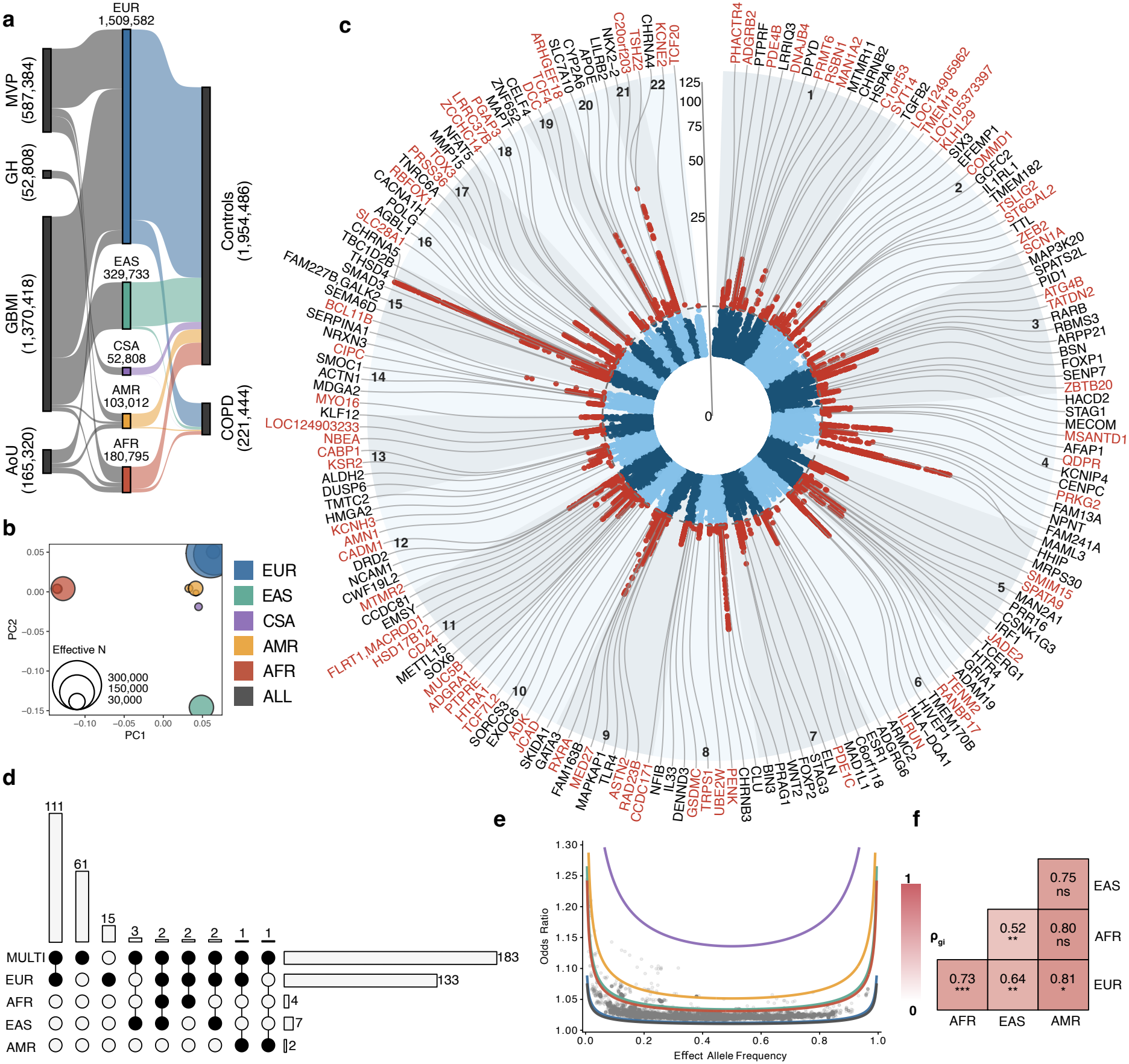
Multi-population genetic discovery for COPD. (a) Sankey diagram demonstrating the population composition of each contributing cohort as well as the number of people with and without COPD in each population group. (b) Scatterplot demonstrating the per-cohort effective sample size of each contributing study. The x- and y-axes represent the first and second axes of genetic variation derived from MR-MEGA. (c) Circular Manhattan plot of the multi-population genome-wide association study meta-analysis. P-values are derived from the fixed-effects, inverse-variance weighted meta-analysis. The dashed grey line represents genome-wide significance (*P <* 5 × 10^−8^). The y-axis reports − log_10_(*P*) values presented on a logarithmic scale. The outer track lists the nearest gene at genome-wide significant loci. Novel loci are annotated with red text. Three novel intergenic loci (lead variants rs7599976, rs76849161, and rs2031830) are not labeled. (d) Upset plot demonstrating the overlap in loci in the multi-population and population-specific meta-analyses. The vertical bars represent the number of overlapping loci; the horizontal bars represent the total number of loci identified in that population. The 184 independent loci in the multi-population meta-analysis collapsed to 183 regions after merging across population groups. (e) Trumpet plot demonstrating the effect size estimate (y-axis) versus the effect allele frequency for credible set variants identified in the multi-population meta-analysis. The colored lines represent the estimated power in each population based on *α* = 5 × 10^−8^ and *β* = 0.20. (f) Heatmap demonstrating Popcorn-estimated cross-population genetic impact correlations. Asterisks indicate that the genetic impact correlation was significantly different from 1 between populations (*: *P <* 0.05; **: *P <* 0.01; ***: *P <* 0.001).

We performed statistical fine-mapping and variant annotation to identify putatively causal variants that may elucidate COPD biology. The median credible set size was 33 variants for the multi-population meta-analysis (IQR: 12-59); 29 variants for the meta-analysis among individuals most genetically similar to the 1000 Genomes [17] European reference population (EUR) (IQR 11-80); 12 variants for the meta-analysis among individuals most genetically similar to the 1000 Genomes African reference population (AFR) (IQR: 7-18); 31 variants for the meta-analysis among individuals most genetically similar to the 1000 Genomes East Asian reference population (EAS) (IQR: 10-57); and 65 variants for the meta-analysis among individuals most genetically similar to the 1000 Genomes Admixed American reference population (AMR) (IQR: 33-96) (Extended Data Fig. 2; Supplementary Table 4). Credible set variants had modest effects (OR *<* 1.05) across the allele frequency spectrum, near the lower limit of detection in the multi-population meta-analysis (Fig. 1e). A smaller subset of variants with effect allele frequencies of approximately 0.1-0.3 had larger effects (OR ≈ 1.08–1.14), while the largest effects (OR *>* 1.15) were confined to low-frequency variants.

In the multi-population meta-analysis, we identify 10 single-variant credible sets including rs34712979 at *NPNT*, rs429358 at *APOE*, and rs6011779 at *CHRNA4*. Twenty-seven credible sets contained functional variants. These included a high confidence association between COPD and rs2943516 in a five variant credible set (PIP*_rs_*_2943516_ = 0.94). rs2943516 is a missense variant within *MUC5B* which encodes a mucin protein that is secreted by airway secretory and goblet cells and is required for mucociliary clearance of inhaled particles and pathogens [18]. Smoking reduces MUC5B relative to MUC5AC in the airway epithelium [19], and a higher airway MUC5AC:MUC5B ratio has been shown to associate with poorer lung function and increased COPD exacerbations in the SPIROMICS cohort [20]. While a gain of function variant (rs35705950) at the MUC5B locus is a risk factor for idiopathic pulmonary fibrosis [21] and a MUC5B pQTL (rs140324259) has previously been linked to chronic bronchitis [22], the relationship between missense variants in *MUC5B* and COPD has not been previously described.

### Population genetics of COPD

Recent studies have demonstrated that variant effects are largely conserved across genetically inferred population groups [23]; however, the extent to which COPD heritability and genetic architecture are conserved across populations has yet to be established. We therefore compared the genome-wide and locus-based genetic architecture of COPD across population groups. We estimated SNP-based heritability of COPD using linkage disequilibrium score regression (LDSC). Observed-scale heritability estimates were 0.03 (SE: 0.008) for the EAS meta-analysis, 0.08 (SE: 0.01) for the AFR meta-analysis, and 0.08 (SE: 0.003) for the EUR meta-analysis. Based on a COPD population prevalence of 10.2-15.6% [24], liability scale heritability estimates were 3.5-4.1% for EAS, 8.1-9.3% for AFR, and 8.1-9.3% for EUR which is consistent with prior estimates of clinically diagnosed COPD [8].

We next utilized Popcorn [25], which estimates cross-population genetic correlations while accounting for differences in linkage disequilibrium and allele frequency, to quantify the extent to which genetic effects were shared across populations. Genetic impact correlations ranged from 0.52 between the EAS and AFR population groups to 0.81 between the EUR and AMR groups (Fig. 1f; Supplementary Table 5) and were significantly different from 1 (*P <* 0.05) in 4/6 pairwise comparisons. These data indicate that COPD genetic effects are not completely shared across populations, even after accounting for differences in LD and allele frequency. This does not necessarily represent differences in genetic architecture alone; rather, it likely reflects the combination of variance in phenotype ascertainment, environmental exposures, and gene-environment interaction between the population groups.

To systematically assess locus-specific population related heterogeneity, we performed multi-population meta-regression analysis using MR-MEGA which partitions allelic effects across axes of genetically inferred population groups and a residual axis that reflects differences in environmental effects or study design (Methods; Supplementary Table 6). We identified 9 COPD lead variants with significant evidence for population-related heterogeneity (*P <* 4.95 × 10^−4^, Bonferroni corrected for 101 MR-MEGA lead variants). By contrast, we identified no lead variants with significant evidence of residual heterogeneity.

### Relationship between COPD and spirometrically defined lung function

COPD is physiologically defined by airflow obstruction which is measured by the ratio of forced expiratory volume in one second (FEV_1_) to forced vital capacity (FVC). We therefore sought to understand the genetic relationship between COPD and lung function traits to delineate the degree to which COPD heritability and biological pathways are disease-specific or shared with lung function. We first estimated global genetic correlations between COPD and spirometric traits (Fig. 2a; Extended Data Fig. 3). Consistent with clinical observations, COPD was inversely correlated with FEV_1_ (*r_g_* = −0.36; SE = 0.02), FVC (*r_g_* = −0.19; SE = 0.02), FEV_1_/FVC (*r_g_* = −0.37; SE = 0.02), and peak expiratory flow (PEF) (*r_g_*= −0.29; SE = 0.02). As the GWAS of spirometric traits were adjusted for smoking, we used summary statistic-based approaches to adjust our meta-analysis for lifetime smoking index [26], which combines the contributions of age of smoking initiation, pack years of smoking, and age of smoking cessation into a single index, and identified a high global *r_g_* with COPD (0.75). Adjusted global *r_g_* estimates between COPD adjusted for lifetime smoking index and spirometric traits were: −0.54 for FEV_1_ (SE = 0.03); −0.29 for FVC (SE = 0.03); −0.55 for FEV_1_/FVC (SE 0.04); and −0.43 for PEF (SE = 0.04), suggesting that COPD shares a moderate degree of genetic overlap with measures of pulmonary function. Motivated by these analyses, we sought to quantify the shared SNP-based heritability between COPD and spirometrically defined lung function. Using genomic structural equation modeling, we estimated that approximately 12% of COPD SNP-heritability was attributable to FEV_1_/FVC ratio (Standardized *β* = −0.35, SE = 0.02; *β*_1_^2^ = 0.12; Fig. 2b).

**Fig. 2.**
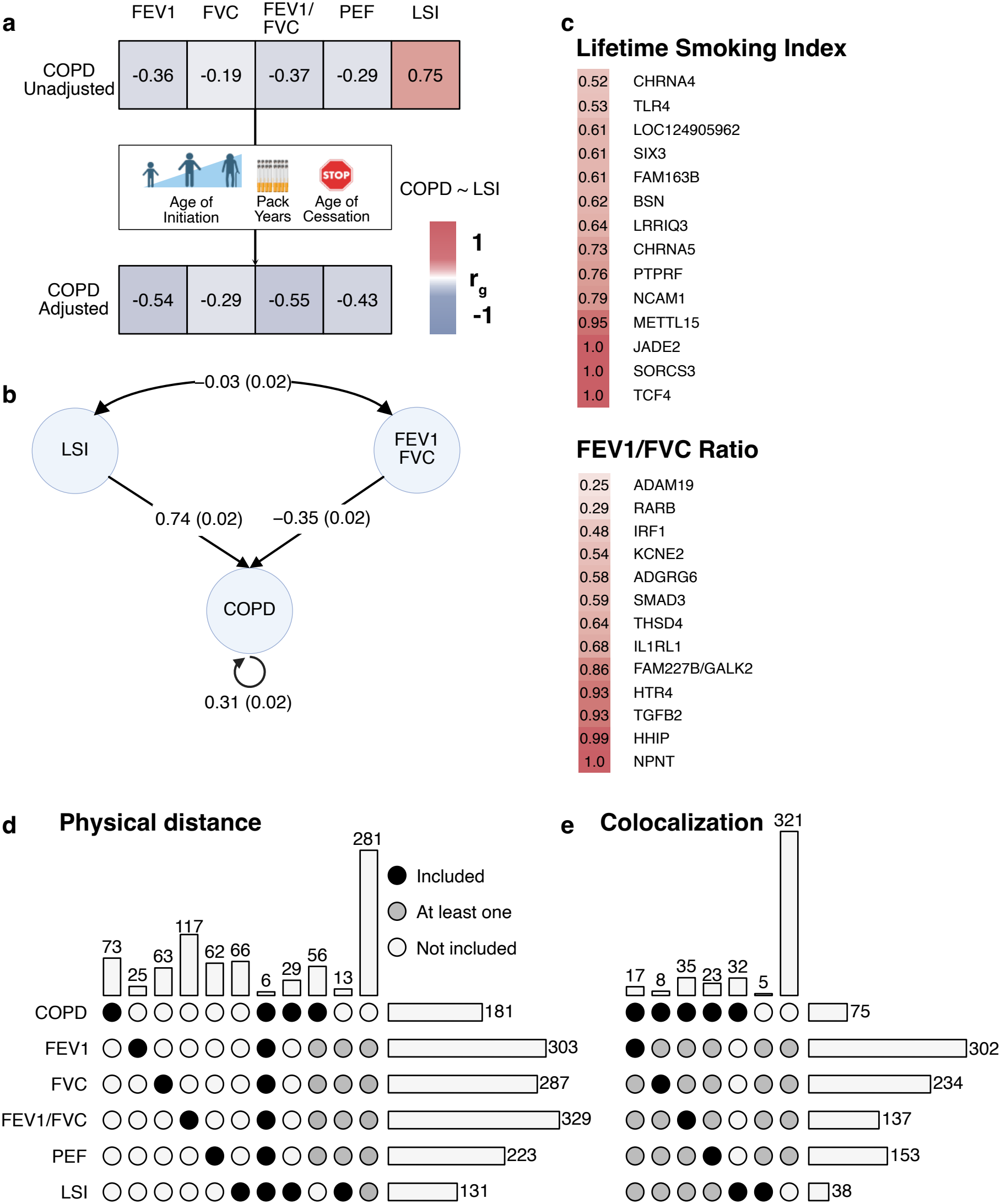
Shared genetic architecture of COPD, lung function, and smoking. (a) Unadjusted and adjusted global genetic correlations between COPD, spirometry traits, and lifetime smoking index. (b) Genomic structural equation model of COPD, lifetime smoking index (LSI) and FEV_1_/FVC. Straight arrows, standardized coefficients (SE) from joint regression, which when squared approximate the proportion of COPD SNP-based heritability attributable to each trait (LSI, 55%; FEV_1_/FVC, 12%); curved arrow, genetic correlation; circular arrow, proportion of COPD SNP-based heritability explained by neither trait (31%). (c) Loci where a significant proportion of SNP-based heritability is shared between COPD and FEV_1_/FVC ratio or lifetime smoking index. Rectangles report *r*^2^ = *ρ*^2^ and are shaded according to their strength of association. Loci are labeled with the nearest gene. (d) Upset plot showing the number of common genome-wide significant loci shared between COPD, spirometry traits, and smoking based on physical distance. Selected combinations are shown; columns are not mutually exclusive and do not sum to the row totals. Black, trait included; white, trait not included; grey, at least one of the grey traits included. (e) Upset plot showing the number of causal variants shared between COPD, spirometry traits, and smoking based on Bayesian colocalization analysis. Variants were reported if the posterior probability for colocalization was *>* 0.7.

To further resolve the common and diverging genetics between COPD, lung function, and smoking, we applied two complementary locus-level approaches: Local Analysis of [co]Variant Association (LAVA), which estimates local genetic correlation and the degree to which SNP-based heritability is shared between two traits, and multi-trait colocalization, which evaluates whether traits have shared causal genetic architecture. We identified 13 regions where a significant proportion of SNP-based heritability for clinically diagnosed COPD was shared with FEV_1_/FVC ratio and 43 regions where there was a high posterior probability (*>* 0.7) for colocalization between clinically diagnosed COPD and at least one spirometric trait (Fig. 2c-e; Supplementary Tables 7-10). Specifically, 35 COPD regions colocalized with the FEV_1_/FVC ratio compared with only 8 regions that colocalized with FVC, suggesting this shared architecture was specific to airflow obstruction rather than to lung volume. Furthermore, the genes nearest these loci implicate developmental programs governing airway and alveolar patterning alongside extracellular matrix (ECM) composition, including *HHIP*, *NPNT*, *RARB*, *TGFB2*, *SMAD3*, *THSD4*, *ADGRG6*, and *ADAM19*, with concordant enrichment for ECM organization and TGF-*β* superfamily signaling (Extended Data Fig. 4).

### Relationship between COPD and smoking

Smoking is the largest clinical risk factor for COPD and is a highly heritable behavioral trait. We therefore sought to understand the shared genetic architecture between clinically diagnosed COPD and smoking traits. COPD was positively correlated with lifetime smoking index (*r_g_* = 0.75; SE = 0.02), smoking initiation (*r_g_*= 0.61; SE = 0.02), cigarettes smoked per day (*r_g_* = 0.57; SE = 0.02), and inversely correlated with age of smoking initiation (*r_g_* = −0.59; SE = 0.02) (Extended Data Fig. 3). 55% of SNP-based heritability for COPD was attributable to lifetime smoking (Standardized *β* = 0.74, SE = 0.02; *β*_1_^2^ = 0.55; Fig. 2b), meaning that 67% of SNP-based heritability of COPD was shared with either spirometrically defined lung function or lifetime smoking with the remaining third being disease specific. These results were concordant with estimates of 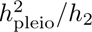 [27], which estimated that 66% of the heritability of COPD was pleiotropic with both lifetime smoking index and FEV_1_/FVC (SE = 2%), with the remaining 34% disease-specific.

We identified 14 regions where a significant proportion of SNP-based heritability for clinically diagnosed COPD was shared with lifetime smoking index, and 33 regions where there was a high posterior probability for colocalization between clinically diagnosed COPD and lifetime smoking index, with nearest genes concentrated in nicotinic acetylcholine receptor signaling (*CHRNA4*, *CHRNA5*) and in neuronal and synaptic function more broadly (*NCAM1*, *BSN*, *SORCS3*, *TCF4*, *PTPRF*) (Extended Data Fig. 4). Together, these results demonstrate that a substantial proportion of COPD heritability is shared or mediated through smoking and underlying pulmonary mechanics. However, a meaningful disease-specific proportion remains after accounting for the traits that define the disease and the largest clinical risk factor.

### Consensus locus assessment identifies candidate genes expressed across lung cell populations

To connect COPD-associated loci with candidate effector genes, we integrated statistical fine-mapping and computational gene-prioritization evidence with a structured review of locus-specific genetic and functional evidence implemented via an agentic approach (Methods; Extended Data Fig. 5). This process yielded 179 unique prioritized genes for downstream analyses (Supplementary Table 11; https://ampregnall.github.io/copd-development-gwas/). We next examined the cell type resolved expression patterns of these genes in single-cell profiles from adult healthy lung donors. Prioritized genes exhibited distinct expression patterns across epithelial, endothelial, mesenchymal, myeloid, and lymphoid populations (Fig. 3a), including a cluster of highly expressed genes in ciliated cells whose expression was not detected in GTEx bulk expression data (Supplementary Table 12). These patterns localized candidate genes to multiple cellular compartments of the lung rather than to a single dominant cell population, consistent with the hypothesis that COPD is a clinically heterogeneous and polygenic disease, and highlight the importance of cell-type resolution for understanding disease biology. Overall, 92% of prioritized genes were reliably detected in adult lung samples. Genes prioritized at newly identified COPD loci included *PDE4B*, a regulator of inflammatory signaling expressed in several lineages, and *CD44*, a hyaluronan receptor implicated in the resolution of inflammation [28, 29]. The non-detected gene pool included several genes involved in central nervous system processes such as nicotinic (*CHRNA2*, *CHRNA4*, *CHRNB2*, *CHRNB3*) and dopaminergic (*DBH*, *DRD2*) signaling.

**Fig. 3.**
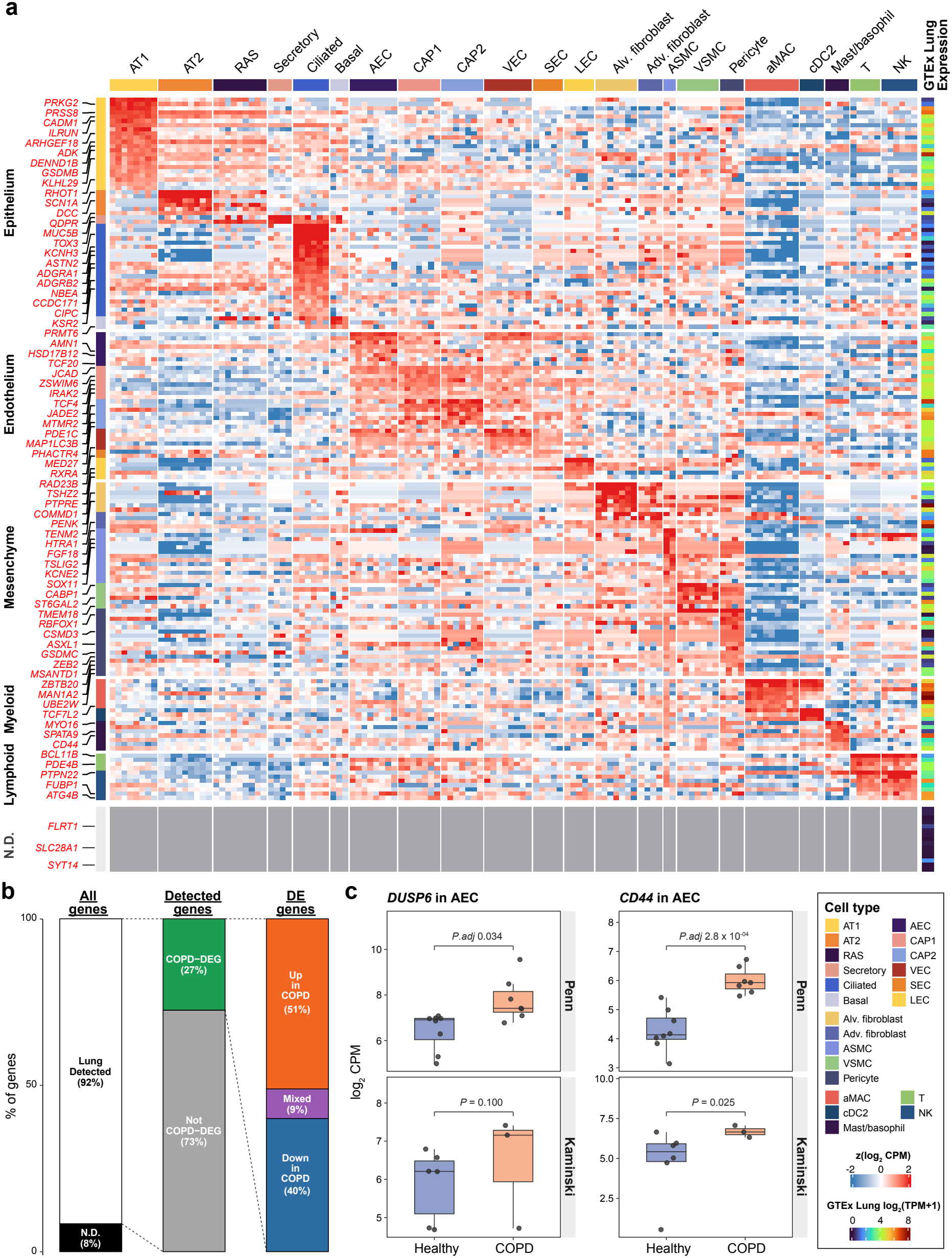
Expression of GWAS prioritized genes in healthy and diseased lungs. (a) Heatmap demonstrating pseudobulk expression profiles of GWAS prioritized genes reported as a Z-score across healthy donor × cell type columns. Novel GWAS hits are highlighted in red on the left-hand side heatmap while the right-hand side of the heatmap shows bulk expression levels of the GWAS prioritized genes in the GTEx lung V8. Genes are ordered by the cell type of maximal expression. Genes that were not reliably detected (N.D.) are shown in grey. (b) Barchart outlining the proportion of GWAS prioritized genes that are detected in lung, differentially expressed between samples from patients with COPD and healthy donors, and the cell-type specific direction of change for differentially expressed genes. (c) Differential expression of *DUSP6* and *CD44* in arterial endothelial cells in two cohorts comparing samples from patients with COPD and healthy donors. Differential expression was tested separately in each cohort with limma-voom (COPD vs healthy). Points represent donors with sufficient arterial endothelial cells for analysis (Penn, n = 8 healthy and 7 COPD; Kaminski, n = 6 healthy and 3 COPD).

To determine how expression of prioritized genes varied between healthy adults and those with COPD, we compared pseudobulk expression profiles in adults with COPD and healthy controls (Methods), finding that 27% were differentially expressed between healthy and COPD donors in at least one cell type. Of these disease-associated genes, 51% were classified as increased, 40% as decreased, and 9% exhibited mixed directionality across cell types (Fig. 3b; Supplementary Table 12). Arterial endothelial cells (AECs) illustrated this disease-associated differential expression: *DUSP6* and *CD44* expression were higher in COPD compared to healthy controls. To determine if these results were generalizable beyond our cohort, we analyzed healthy and COPD samples from an independent cohort (‘Kaminski’) using a similar approach [30]. Both genes recapitulated the same direction of difference in AECs from the Kaminski cohort (Fig. 3c). Of the 30 genes differentially expressed in a cell type represented in both cohorts, 17 were supported in the multi-cohort meta-analysis in the same cell type (Supplementary Table 12). Together, these findings define cellular contexts for prioritized genes and identify a subset whose expression also differs in established disease.

### COPD-prioritized genes participate in temporally distinct postnatal expression programs

Lung developmental and early life events have long been implicated in the pathogenesis of COPD. We therefore mapped COPD-prioritized genes to age-associated expression programs defined in the companion atlas of human postnatal lung development to examine when and where these candidates are expressed during lung maturation [14]. Prioritized gene-cell type combinations were mapped to six temporal clusters which resolve several early-expressed trajectories, including rapid decreases after birth, more gradual declines, and transient increases followed by later decline, together with two later-expressed trajectories (Fig. 4a). Among prioritized genes detected in the developmental atlas, 52% exhibited age-associated differential expression. Of the age-associated genes, 57% were classified as early expressed, 22% as late expressed, and 21% exhibited a mixed pattern (Fig. 4b; Supplementary Table 12). Among genes prioritized at newly identified COPD loci, *FGF18* and *SOX11* have established roles in lung development, with *FGF18* implicated in alveolar growth and elastogenesis and *SOX11* in fetal lung morphogenesis. As a sensitivity analysis, we also performed gene prioritization using FLAMES plus nearest gene (Methods); the results were robust to gene prioritization method (Extended Data Fig. 6). These patterns place newly prioritized COPD candidates within both broadly shared and cell-type-dependent maturation programs, suggesting that their potential contributions to susceptibility may involve multiple cellular contexts and developmental windows.

**Fig. 4.**
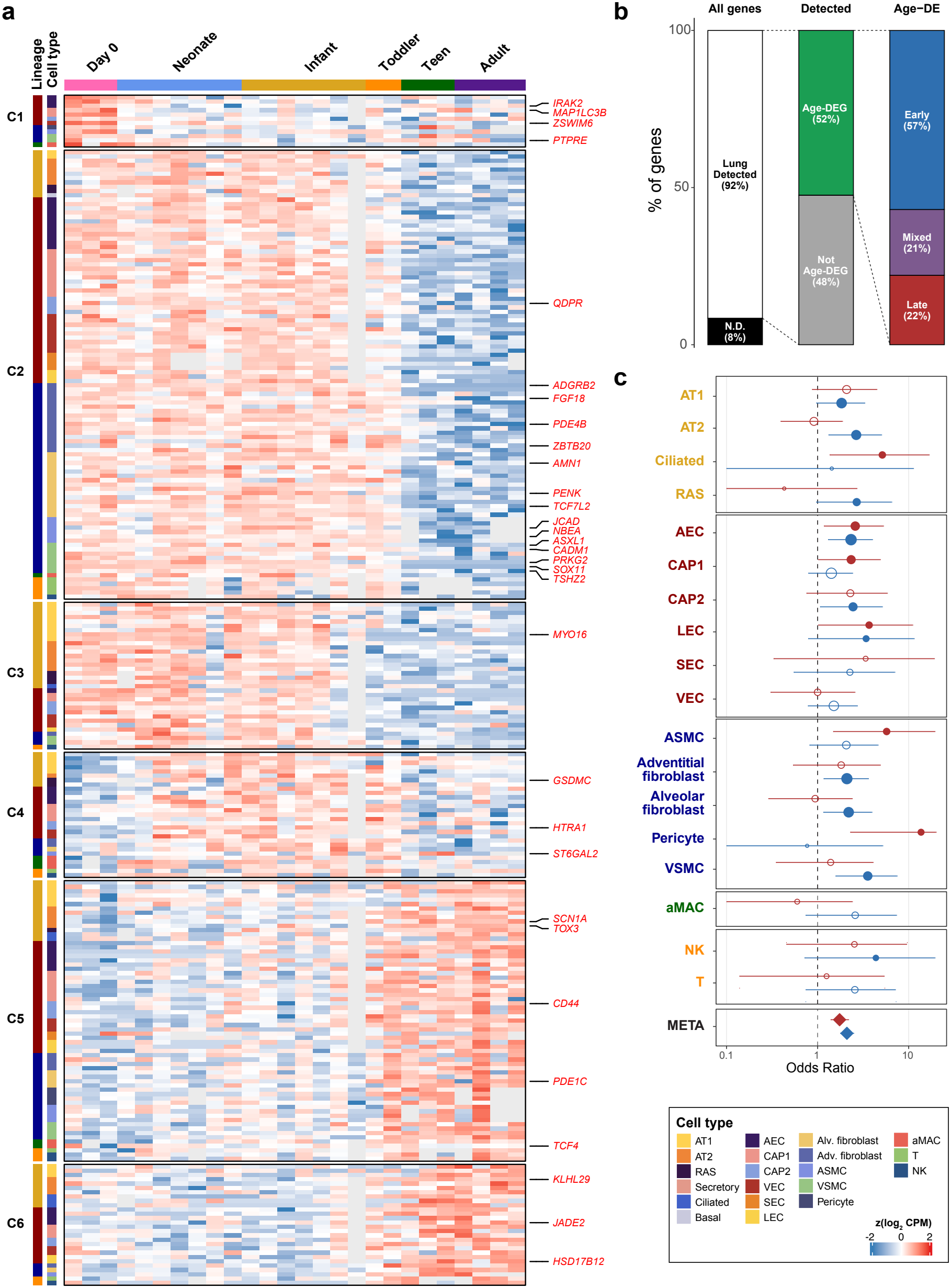
Postnatal expression patterns of GWAS prioritized genes. (a) Pseudo-bulk expression profiles of GWAS prioritized genes reported as Z-score of the log-transformed count per million. Genes were mapped onto the six developmental trajectories identified in a developmental lung atlas[14]. Novel genes are shown in red. For genes that were differentially expressed in multiple cell types, only the top observation by trajectory amplitude is labeled. (b) Proportion of GWAS prioritized genes exhibiting age-associated expression patterns. (c) Enrichment of GWAS-prioritized genes in early (blue) and late (red) developmental programs within each cell type, relative to an expression-matched background. Each detected prioritized gene was matched to the 10 detected non-prioritized genes closest in mean log2 CPM, and program membership was compared by Fisher’s exact test. Points show odds ratios with 95% confidence intervals; point size scales with the number of prioritized genes in the program, and filled points are FDR *<* 0.10 (Benjamini-Hochberg across cell types within each program). Diamonds show Mantel-Haenszel pooled odds ratios across the 18 cell types tested.

To determine whether COPD prioritized genes were overrepresented in developmentally regulated programs, we tested their enrichment in cell type-specific early- and late-expressed gene sets. The pattern varied by cell population: early-expressed sets showed enrichment in several alveolar epithelial, endothelial, and mesenchymal populations, whereas late-expressed enrichment was prominent in ciliated cells, airway smooth muscle cells, and pericytes with smaller effects in arterial, capillary (CAP1), and lymphatic endothelial cells (Fig. 4c). Meta-analyzed results across all cell types were significant for both early- and late-expressed sets (early: OR 2.10, 95% CI 1.77-2.49, *P* = 1.8 × 10^−17^; late: OR 1.74, 95%CI 1.39-2.19, *P* = 1.4 × 10^−6^). Thus, COPD-prioritized genes were represented in both early and later developmental programs, with the temporal pattern depending on cellular context.

### Transcription factor regulatory networks link COPD-prioritized genes to developmental and disease-associated expression

To identify candidate transcriptional regulators of these genes, we tested whether transcription factor (TF) regulons in the developmental atlas were enriched for COPD GWAS prioritized genes. Of the 310 TF regulons tested, 31 had an overrepresentation of COPD prioritized genes (FDR *<* 0.10 and at least five prioritized genes; Fig. 5a; Supplementary Table 13). The genes that encode 3 of the corresponding TFs (*NFIB*, *KLF12*, and *SOX6*) were themselves COPD GWAS prioritized genes, connecting prioritization of the TF with enrichment of prioritized genes in its regulon (Fig. 5a). To identify cellular contexts in which these candidate regulators might contribute to lung development and disease, we evaluated *NFIB*, *KLF12*, and *SOX6* expression and inferred regulon activity across lung cell populations. Developmental trajectories varied by TF and cell type, with early postnatal activity followed by lower activity toward adulthood in multiple structural populations (Extended Data Fig. 7a,b). We then assessed disease-associated expression of these regulon target gene sets, finding increased NFIB and KLF12 regulon scores in AT2 cells and increased KLF12 scores in AECs and CAP1 cells in COPD (Extended Data Fig. 7c). We focused subsequent analyses on AT2 and arterial endothelial cells as epithelial and vascular contexts in which developmental regulation coincided with disease-associated changes in selected candidate regulons (Fig. 5b,c). Regulon target gene expression was higher in COPD compared to healthy controls for the NFIB and KLF12 regulons in AT2 cells (P = 0.005 for each), and for the KLF12 regulon in AECs (P = 0.002). These findings identify selected developmental regulon target sets whose expression is increased in COPD.

**Fig. 5.**
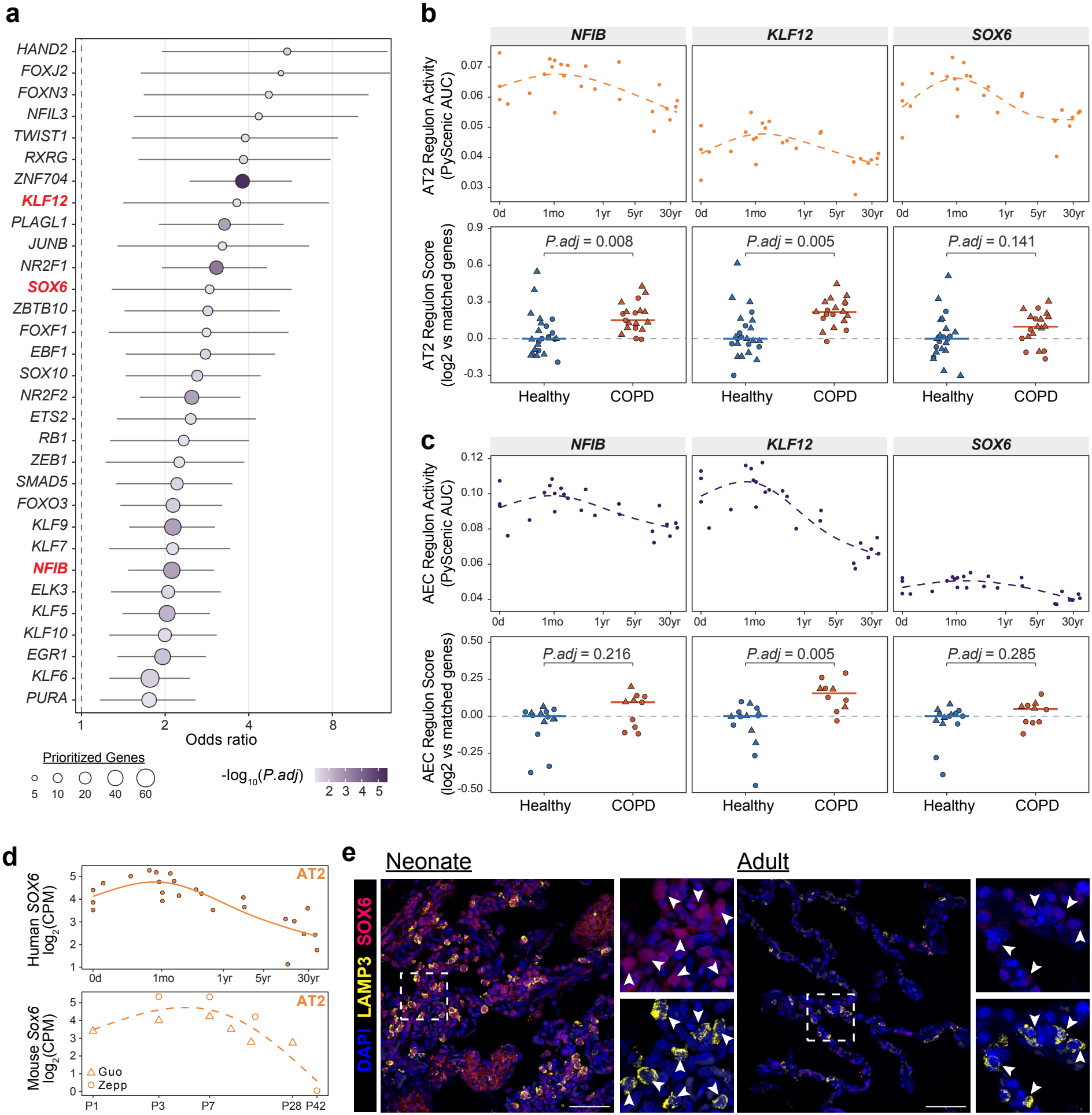
COPD prioritized transcription factors regulate developmentally expressed gene sets that are reactivated in COPD. (a) 310 pySCENIC regulons were evaluated for over-representation of COPD prioritized genes using a two-sided Fisher’s exact test, with Benjamini-Hochberg adjustment across all 310. The 31 TFs with P.adj *<* 0.10 and at least five prioritized genes in the regulon are plotted (odds ratio, log scale, with 95% CI); point size, number of prioritized genes; fill, -log10(P.adj). Regulons where the TF was itself genetically prioritized are highlighted in red. (b,c) NFIB, KLF12 and SOX6 regulons in AT2 cells (b) and AECs (c). Top, regulon activity (median pySCENIC AUC per donor) over postnatal development; dashed line, natural-spline fit. Bottom, regulon target scores in adult healthy and COPD lungs (mean log2 CPM of regulon targets minus an expression-matched background, centred on each cohort’s healthy median). Points are donors; circles, Penn cohort; triangles, Kaminski cohort. Bars, median. Two-sided Wilcoxon rank-sum test, COPD vs healthy, donors pooled across cohorts; P values are Benjamini-Hochberg adjusted across 30 tests (3 TFs and 10 cell types shared between cohorts). (d) SOX6 expression in AT2 cells across postnatal development in human (top) and mouse (bottom) postnatal data sets. (e) Immunofluorescence for SOX6 (red) with the AT2 marker LAMP3 (yellow) and DAPI in neonatal and adult human lung. Dashed boxes indicate inset panels, arrowheads indicate AT2 cells. Scale bar, 50 µm.

### *SOX6* exhibits a shared developmental expression pattern in human and mouse AT2 cells

*SOX6* provided a candidate for closer examination because it was genetically prioritized and its inferred regulon was enriched for other COPD-prioritized genes. In human AT2 cells, *SOX6* expression rose during early postnatal life and subsequently declined toward adulthood. Mouse AT2 profiles from two published developmental datasets showed a broadly similar pattern, with higher expression during early postnatal stages and lower expression at later ages (Fig. 5d) [31, 32]. These observations support a shared developmental pattern across species. To determine whether this developmental pattern was also evident at the protein level, we co-stained neonatal and adult human lung tissue samples for SOX6 and the AT2 marker LAMP3. SOX6 was robustly detected in LAMP3-positive AT2 cells in neonatal human lung and was weaker in adults (Fig. 5e). Together, the genetic prioritization, enrichment of the inferred regulon, and developmental expression in human and mouse AT2 cells identify SOX6 as a candidate effector gene linking lung maturation with susceptibility to adult lung disease and demonstrate the importance of understanding the cellular and temporal contexts for expression of genetically prioritized genes.

## Discussion

Our findings support a model in which genetic contributions to smoking behavior, lung development, and tissue maintenance and repair together modulate the risk for clinically defined COPD. This convergence gives biological structure to the disease’s heterogeneity, connecting inherited susceptibility to distinct processes operating in different cellular contexts at different stages of life. Established and newly prioritized candidate genes illustrate this diversity: *SERPINA1* links susceptibility to protection from proteolytic injury; *MUC5B* and *ARMC2* implicate mucus handling and ciliary function; and *IL33*, *IL1RL1*, and *PDE4B* implicate inflammatory signaling. Developmental regulators and extracellular matrix genes extend this framework to the construction and structural integrity of the lung. This developmental connection is supported across the candidate gene set: more than half of lung-detected prioritized genes change expression with age, with enrichment in both early- and late-expressed programs across distinct cell populations. Together, these findings place lung maturation within the broader architecture of inherited COPD susceptibility and identify cellular contexts in which developmental and adult disease processes may intersect. Differences established during lung development could influence the consequences of subsequent exposure, while variation in airway defense, inflammation, and repair could modify how injury accumulates over the lifespan. The resulting synthesis provides a biological basis for investigating COPD as the convergence of multiple, potentially interacting mechanisms whose contributions depend on cellular context and stage of life.

Linking GWAS variants to their effector genes remains a central bottleneck in translating associations into mechanisms and therapeutic targets. Existing approaches integrate variant-to-gene evidence with gene-network convergence across loci [33–35]. Agent-based systems are increasingly used to explore biological data [36]. Although these approaches do not necessarily replace traditional workflows, they can help to identify loci where multiple genes offer a plausible mechanism. At the *WNT2* /*CFTR* locus (7q31.2), the supervised agentic method prioritized *WNT2*, a canonical regulator of lung morphogenesis. In contrast, the MR-MEGA lead variant, which showed population-related heterogeneity, indexed *CFTR*. Clinical trials premised on acquired CFTR dysfunction in patients with COPD have not met their primary endpoints [37, 38]. Here the two candidate genes imply entirely different pathologic mechanisms and treatment strategies (restoring epithelial anion transport, or modulating a morphogen pathway) and the genetic signal alone cannot distinguish them.

Prioritized genes must also be considered in the context of disease state. One proposed framework divides COPD into etiotypes including cigarette smoking and developmentally driven disease; our analysis resolves these into separate genetic programs. 55% of COPD SNP-heritability is attributable to lifetime smoking behavior as measured by LSI and 12% to FEV_1_/FVC ratio. These two sets also differ in biological process. Genes prioritized at loci shared with FEV_1_/FVC impact airway and alveolar patterning and matrix composition (*HHIP*, *NPNT*, *SMAD3*, *THSD4*), while those shared with LSI play a role in nicotinic signaling and neuronal processes (*CHRNA5*, *NCAM1*, *TCF4*). The partitioning, therefore, is both statistical and biological.

Candidate genes, however, do not define where, when or how genes act. We therefore examined cell-type specific expression patterns in GWAS prioritized genes that span epithelial, endothelial, mesenchymal and immune populations. This includes a subset of genes expressed in ciliated and secretory cells whose expression is not captured in traditional bulk expression data sets, including the novel COPD GWAS gene *MUC5B*. Furthermore, we identified that 27% of lung-expressed GWAS prioritized genes differed in expression between healthy and COPD lungs in at least one cell type. These observations connect each prioritized gene with the transcriptional state of disease, determining the cell type in which it is expressed and, where it differs in disease, the direction of that difference.

Gene expression has a timing as well as a location. Prenatal and early-life exposures are well-established determinants of reduced adult lung function and COPD [11–13, 39–46]. Our data extend this concept by providing genetic evidence that fundamental developmental processes underlying the formation of lung tissue in early life lay the groundwork for susceptibility to disease later. In scRNA-seq data from developing lungs, we find that more than half of GWAS prioritized genes detected in the lung show age-dependent expression, and these are over-represented in developmentally regulated programs. These analyses suggest that candidate genes contribute to the genetics of adult lung function and disease by shaping the growth and patterning of the lung in childhood.

Prioritized genes expressed across every major lung compartment raise the question of whether these genes share regulators. Of 310 transcription factor regulons inferred from the postnatal atlas, 31 were over-represented for genes prioritized at COPD loci, and the genes encoding three of the TFs (*NFIB*, *KLF12* and *SOX6*) were themselves among the prioritized genes. The combination of TF prioritization and regulon enrichment offers a way to identify candidate regulators of distributed genetic susceptibility. For example, *SOX6* is a prioritized COPD gene and the SOX6 regulon is enriched for other disease prioritized genes; its role in COPD is supported by a previously reported association with lung function [47]. In humans *SOX6* expression in AT2 cells rises through early postnatal life and declines in adulthood, a pattern which is corroborated in murine AT2 cells and confirmed at the protein level. Global knock-out of *Sox6* in mice results in neonatal respiratory failure, but the mechanism driving this is not established [48]. Cell-type and stage-specific perturbation will establish whether and when SOX6 acts within the lung to influence disease susceptibility.

Our study has several limitations. First, in order to capture the full spectrum of clinical disease, COPD case status was defined using clinical diagnosis codes; these can vary based on practice patterns, and we cannot fully separate such variation from the genetic architecture. Second, contributing summary statistics were not adjusted for smoking status. We modeled the genetic overlap between COPD and LSI, but residual confounding at the level of individual loci cannot be fully excluded. Third, our gene prioritization combined established computational approaches with an agentic literature-review system that has not been benchmarked against gold-standard effector genes; however, sensitivity analyses performed with gene prioritization based on FLAMES plus nearest gene recovered the same pattern. Finally, comparisons between healthy and COPD lung were cross-sectional and based on nine and seven donors respectively, and our integration with single-cell transcriptomic data relied on genes detected in lung tissue. We cannot exclude the possibility that some prioritized genes which are detected in the lung act primarily through non-pulmonary mechanisms or in cell populations underrepresented in our atlas.

Clinically diagnosed COPD arises from genetically separable processes, which large-scale multi-population discovery combined with single-cell transcriptomic data allows us to distinguish. By tracing candidate genes from GWAS loci through cell-type-specific expression in healthy, developing, and diseased lung, we provide temporal and cellular resolution that bulk expression data and spirometric endpoints cannot provide. The resulting dataset and analytic paradigm offer a tractable foundation for evaluating candidate disease mechanisms, stratifying patients into biologically coherent subgroups, and nominating new therapeutic targets. Anchoring future functional and translational work across these axes will accelerate the path from GWAS association to molecular therapy for one of the world’s leading causes of death.

## Methods

### Study populations

Summary statistics for clinically diagnosed COPD were obtained from the All of Us Research Program [15], U.S. Department of Veterans Affairs Million Veteran Program [7], Genes and Health [16], and the Global Biobank Meta-Analysis Initiative [8] (Supplementary Table 1). Cohort-specific phenotypes were based on International Classification of Disease, PheCode, or PheCodeX codes. Contributing studies were adjusted for age, sex, and genetic principal components; however, they were not adjusted for smoking traits. Following recommendations from the National Academies of Sciences, Engineering, and Medicine [49], we describe participants by genetic similarity to 1000 Genomes Project (1KG) reference super-populations. We refer to these groups as AFR, AMR, CSA, EAS and EUR. These labels describe genetic similarity to reference populations and are not proxies for race, ethnicity or geographic origin.

### Genome-wide association study meta-analysis

Meta-analysis was performed using a custom Nextflow pipeline which utilizes or adapts publicly available software packages (https://github.com/ampregnall/nf-meta-gwas). Prior to meta-analysis, summary statistics were harmonized using the Python package gwaslab [50] with the following steps: inference of genome build, liftover from GRCh37 to GRCh38 using the University of California, Santa Cruz (UCSC) hg19 to hg38 chainfile (if required), removal of palindromic and multi-allelic single nucleotide polymorphisms, left alignment of insertions/deletions to the UCSC-release of the hg38 human reference genome, and normalization of effect and non-effect alleles to the human reference genome. Linkage disequilibrium score regression (LDSC) was then performed to evaluate for genomic inflation in each cohort, and test statistics were corrected if the LDSC intercept, *â*, was *>* 1 as follows [51]

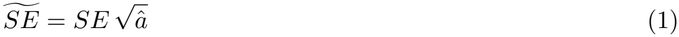

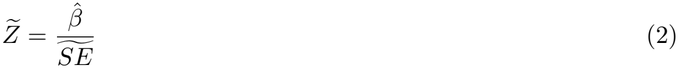

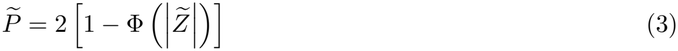

A minor allele count filter was then applied to remove variants with a minor allele count *<* 50. Finally, we performed a fixed-effects, inverse-variance-weighted genome-wide association study meta-analysis within and across populations. Additionally, we performed meta-regression with MR-MEGA (v0.2) using three principal components to assess for population heterogeneity [52]. All summary statistics are presented on GRCh38.

### Locus definition, statistical fine-mapping, and variant annotation

We identified genome-wide significant loci using a two-pass tiling algorithm. In the first pass, variants passing a lenient threshold (*P <* 1 × 10^−5^) were assigned to 50 Kb tiles. Consecutive tiles were iteratively merged until adjacent tiles contained no variants passing the lenient threshold, and the entire locus was retained if it contained a variant with *P <* 5 × 10^−8^. In the second pass, LD *r*^2^ values were extracted using population-matched reference LD panels from Pan-UKBB [53] for all pairwise combinations of lead variants per chromosome. The EUR reference panel was used for the multi-population meta-analysis as EUR comprised the largest contributing population group. Tiles were merged if their boundaries physically overlapped or lead variants had *r*^2^ *>* 0.001. Lead variants were defined as the variant with the most significant P-value following tile merging. We then performed statistical fine-mapping using approximate Bayes factors within the tiled regions to derive 99% credible sets of putatively causal variants [54–56]. Specifically, for each variant *j* in a locus, we computed an approximate Bayes factor

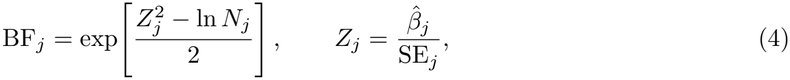

where *N_j_* is the variant’s total sample size. Assuming a single causal variant per locus, posterior inclusion probabilities were

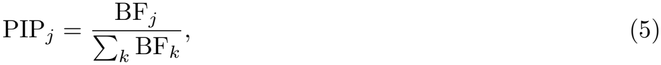

and the 99% credible set was the smallest set of variants, ranked by PIP, whose cumulative PIP was ≥ 0.99. All credible set variants were annotated using Ensembl Variant Effect Predictor v113 [57] using an offline cache and the `--pick` flag to select the most severe predicted consequence per variant.

### Cross-population comparison of genetic architecture

We estimated observed scale SNP-based heritability for each population group using LDSC [51] and population-matched LD reference panels from the Pan-UKBB [53]. For these analyses, we set the sample size equal to the sum of cohort-specific effective sample sizes and the sample prevalence to 0.5. This approach corresponds to a balanced case-control design and mitigates downwardly biased estimates of observed-scale heritability [58]. We converted observed-scale SNP-based heritability to liability scale estimates [59] based on a population prevalence estimate of 10.2-15.6% [24].

We used Popcorn to estimate trans-population genetic effect correlations and genetic impact correlations [25]. Popcorn estimates correlation of causal variant effect sizes in multi-population GWAS while accounting for differences in LD and allele frequencies between populations. To run Popcorn, we retrieved genotype files from the 1000 Genomes Project for AFR, AMR, EAS, EUR, and CSA super-populations and filtered out variants in the Major Histocompatibility Complex region or with a minor allele frequency *<* 0.01 using plink2. We then computed pairwise cross-population LD scores using the popcorn `compute` command with and without the `--gen_effect` flag. The resulting pairwise cross-population LD scores and the within-population meta-analysis summary statistics were used to estimate trans-population genetic correlation with the popcorn `fit` command with and without the `--gen_effect` flag.

### Estimating the contribution of smoking and lung function to the SNP-based heritability of COPD

Using the R package GenomicSEM [60], we regressed the genetic component of COPD jointly on the genetic components of lifetime smoking index and FEV_1_/FVC ratio, which we estimated from multi-variable LDSC in EUR summary statistics. We took the squared standardized regression coefficients as the proportions of COPD SNP-heritability attributable to each trait, and the standardized residual genetic variance as the disease-specific proportion. As a complementary analysis, we utilized the R package pleioh2g to estimate the proportion of liability-scale genetic variance of COPD that is shared with both FEV_1_/FVC ratio and lifetime smoking index [27]. Briefly, pleioh2g utilizes genetic correlation estimates to quantify the shared liability-scale genetic variance between two or more traits. It accounts for sampling noise in genetic correlation estimates using a Monte Carlo bias correction procedure.

### Estimation of global genetic correlation

We used multivariable LDSC as implemented in the GenomicSEM R package [60] to model the LDSC-derived genetic covariance structure and global genetic correlations between COPD [6, 61, 62], FEV_1_, FVC, FEV_1_/FVC ratio, PEF [63], lifetime smoking index [26], smoking initiation, age at smoking initiation, cigarettes per day, and smoking cessation [64]. Genetic correlation analyses were performed with EUR summary statistics and the EUR LD reference panel from the Pan-UKBB [53]. To estimate the smoking-corrected global genetic correlation between COPD and other traits, we used GenomicSEM to regress COPD on lifetime smoking index and estimated the standardized residual genetic covariance between COPD and each trait.

### Local genetic correlation analysis

We used Local Analysis of [co]Variant Association (LAVA) v0.1.0 [65] to estimate local genetic correlations (*ρ*) between COPD and either lifetime smoking index or FEV_1_/FVC ratio using the summary statistics described above. We additionally report *r*^2^ = *ρ*^2^ which is the proportion of genetic variance at COPD loci that could be explained by the local genetic component of the other trait. Because *r*^2^ is symmetric, it quantifies shared local genetic signal and does not imply a direction of effect.

We defined test regions using the 184 locus boundaries from the COPD multi-population meta-analysis. Because LAVA requires population-matched summary statistics and LD reference panels, all analyses used EUR summary statistics and the LAVA-supplied EUR LD reference panel. To identify significant regions, we first performed univariate association testing and carried forward to bivariate testing regions with significant local heritability, defined as *P <* 0.05*/*184 in both COPD and the comparator trait. This resulted in 40 bivariate tests, resulting in a p-value threshold of *P <* 0.05*/*40 to identify significant local genetic correlations between COPD and each trait. To account for sample overlap, we provided LAVA with the estimated sampling covariance (intercepts) from bivariate LDSC calculated using the GenomicSEM package [60].

### Bayesian colocalization analysis

We performed multi-trait Bayesian colocalization analysis between COPD and GWAS of lifetime smoking index [26], FEV_1_, FVC, FEV_1_/FVC ratio, and PEF [63] using the R package HyPrColoc (v0.0.2) [66]. To perform colocalization analysis, we identified lead variants for each trait with the tiling procedure described above and merged loci across traits that overlapped physically. Each region’s boundaries were the minimum and maximum coordinates across the merged loci, giving 795 regions (Supplementary Table 9). Within each region, we extracted effect estimates and standard errors for variants available across all traits. We then ran HyPrColoc with default priors. We considered a posterior probability for colocalization *>* 0.7 strong evidence for colocalization between two or more traits consistent with prior work [66].

### Over-representation analysis

To characterize the biological processes underlying COPD loci that share genetic architecture with lung function or smoking behavior, we performed over-representation analysis (ORA) on loci sharing genetic architecture with FEV_1_/FVC ratio or lifetime smoking index identified via LAVA or Bayesian colocalization analysis. Each locus was represented by its nearest protein-coding gene, and gene symbols were mapped to Entrez identifiers using the R package org.Hs.eg.db [67]. For each group, we tested for over-representation of Gene Ontology biological process, cellular component and molecular function terms with hypergeometric tests implemented in the compareCluster and enrichGO functions of clusterProfiler [68], using all annotated genes in org.Hs.eg.db as the background. P values were corrected for multiple testing with the Benjamini–Hochberg procedure, and terms with an adjusted *P <* 0.05 and *q <* 0.10 were considered enriched. To reduce redundancy among related GO terms, we used the simplify function of clusterProfiler to collapse terms with Wang semantic similarity *>* 0.7 [69], keeping the term with the smallest adjusted P value.

### Gene prioritization

We utilized two complementary approaches to gene prioritization: (1) Finemapped Locus Assessment Model of Effector Genes (FLAMES) plus nearest gene and (2) an agentic gene prioritization pipeline. A summary of each methodology is presented below.

### FLAMES

FLAMES is a framework that integrates SNP-to-gene annotations with biological network annotations in a supervised machine learning model (XGBoost) combined with a linear combination of Polygenic Priority Scores (PoPS) scores to prioritize putative effector genes [33]. As input, we provided 99% credible set variants, MAGMA gene-based association statistics computed using a 1,000 Genomes Project reference panel (GRCh38 build), and PoPS derived from FLAMES-specific feature sets [70, 71]. At loci where FLAMES did not prioritize a gene at or above the recommended 75% precision threshold, the nearest gene was assigned using the Python package gwaslab and a RefSeq reference file.

### Agentic gene prioritization

We created an agentic gene prioritization system to systematically search all loci for evidence linking protein coding genes to COPD and/or smoking behavior and lung function. The following sections describe the architecture and methodology of the agentic gene prioritization system in detail.

### Agents

The agentic gene prioritization system consisted of four agents that were defined with specific prompts which included: (1) title and role; (2) tools available to the agent including Read, Write, WebSearch, WebFetch, Agent, and access to Model Context Protocol (MCP) servers for PubMed, bioRxiv, and Open Targets; (3) biological and study design priors; and (4) specific instructions for executing the pipeline. The specific agents included (1) a synthesis agent that was responsible for orchestrating the review of a locus and synthesizing the evidence into a final prioritized gene, (2) a researcher agent that searched PubMed, bioRxiv, and other resources for evidence linking protein coding genes in/near a locus to COPD, (3) a citation verification agent that verified all citations and claims produced by the researcher agent, and (4) a skeptic agent that critiqued the evidence produced by the researcher agent. The synthesis, researcher, and skeptic agents were run on claude-opus-5.5 with an internal model knowledge cutoff date of June 2026 (Anthropic, San Francisco, CA). The citation agent was run on claude-sonnet-5.5 with an internal model knowledge cutoff date of June 2026 (Anthropic, San Francisco, CA).

### Biological priors

We provided each agent with a set of biological and study design priors to consider when evaluating the evidence base in support of a given gene. Briefly, our priors were: (1) the COPD GWAS meta-analysis utilizes summary statistics that were not adjusted for smoking traits and genetic associations with COPD may therefore reflect neuro-biological pathways affecting smoking initiation, nicotine dependence, cessation, or smoking heaviness; (2) airflow obstruction is central to the definition and pathophysiology of COPD and genetic associations with FEV_1_, FEV_1_/FVC, and related pulmonary-function traits may therefore provide strong evidence for a locus acting through pulmonary biology; and (3) COPD involves heterogeneous inflammatory programs and genes related to immunological pathways may therefore be pertinent. The full prompts used for agent creation are available at https://github.com/ampregnall/copd-development-gwas.

### Gene prioritization process

Genes were prioritized at each locus as follows:

1. **Creation of a locus file**: a markdown document was created for each locus that contained the lead variant, credible set variants that were annotated with their most severe transcript consequence, and prioritized gene candidates that were identified through nearest gene, MAGMA, POPS, Activity by Contact, and FLAMES
2. **Identification of gene candidates**: the synthesis agent queried the Ensembl REST API to identify protein-coding genes within or near the locus boundaries
3. **Querying Open Targets**: the synthesis agent queried Open Targets for each candidate gene to identify genetic association evidence, prior disease associations, locus-to-gene scores, and genetic constraint information (eg, probability of loss-of-function intolerance and loss-of-function observed/expected upper bound fraction).
4. **Performing a literature review**: the synthesis agent dispatched a researcher agent with a list of candidate genes, Open Targets background information, and instructions to evaluate the literature via its tooling for functional evidence connecting a target gene to the trait of interest.
5. **Verifying citations**: a separate agent reviewed all citations and claims made by the researcher agent, evaluating for paper retractions, hallucinated citations, and false or misrepresented claims from papers; citations with quality control concerns were written to an audit file and discarded from subsequent steps of the pipeline.
6. **Critiquing evidence base**: the skeptic agent reviewed all verified citations to evaluate the strengths and weaknesses of the provided evidence.
7. **Synthesis of evidence**: the synthesis agent reviewed all output from the pipeline, summarized the key evidence for or against prioritizing a gene at a particular locus, and made a final recommendation for the prioritized gene.

### Post-hoc review

Two authors (AMP and JDP) independently reviewed the agentic reports for each locus and selected the protein coding gene with the most biologically compelling evidence to support its role in affecting COPD risk. Prioritized gene lists were subsequently compared and disagreements were resolved through consensus discussion about the available evidence. Initial inter-rater agreement was 95.1%. The consensus gene list was used in the subsequent analyses described below. Intergenic loci were excluded (n = 4).

### Classification of lung detected genes

Detection was defined per gene and per cell type from donor-level pseudobulk expression, with the same rule in the developmental and adult datasets. Counts were summed per donor and cell type, normalized, and converted to log2 counts per million (CPM) in edgeR with a prior count of 0.125. A gene was considered detected in a cell type if its log_2_ CPM exceeded 1 in at least 25% of the donors profiled for that cell type and detected in the lung if it was detected in at least one cell type. In the developmental atlas, detection used the 26 donors profiled with 10x Genomics 3’ v3 chemistry. In the adult dataset, detection was assessed using healthy donors so that disease status could not influence it.

### GTEx heat map annotation

Bulk lung expression for each consensus gene was taken from the GTEx v8 gene-level median TPM table [72], using the “Lung” tissue column (median across 578 donor lung samples). Genes were matched by HGNC symbol. Values are displayed as log_2_(Med(*TPM*) + 1). 176 of the 179 consensus genes had a GTEx value.

### Postnatal developmental expression

Developmental expression was analyzed in the accompanying postnatal human lung single-cell atlas [14]. Expression was assessed using pseudobulked data as above. Association with age was tested per gene within each cell type with an edgeR generalized linear model using a natural-spline function of age. A gene was classified as age-associated (age-DEG) in a cell type if it was both detected and the within-cell type FDR *<* 0.05. Age-associated genes were assigned to one of six age-trajectory clusters as reported separately [14] and designated as ‘early-’ or ‘late-expressed’ based on the timing of peak expression of the cluster.

### Prioritized gene developmental over-representation analysis

Within each cell type, every detected GWAS-prioritized gene was matched without replacement to the 10 non-prioritized genes closest in mean expression, yielding an expression-matched background. Over-representation of early- and late-expressed programs was compared between prioritized and background genes by Fisher’s exact test, with Benjamini-Hochberg (BH) correction across cell types (FDR *<* 0.10). Odds ratios were pooled across cell types by the Mantel-Haenszel fixed-effects method.

### Adult healthy and COPD lung expression

Single-cell RNA-seq of lung tissue from 9 healthy donors and 7 donors with COPD was used for the healthy vs COPD analyses. Preprocessing was performed as reported elsewhere [14] and samples were pseudobulked per donor and cell type. Differential expression between COPD and healthy donors was tested in each cell type with limma-voom (model ∼ condition) after expression filtering and normalization. P values were Benjamini-Hochberg adjusted within the prioritized gene set, separately for each cell type. Genes with FDR *<* 0.10 in at least one cell type were designated COPD-DEGs and classified as ‘up in COPD’, ‘down in COPD’, or ‘mixed.’

An independent single-cell dataset with 17 COPD samples and 28 healthy samples [30] was analyzed with the same pseudobulk and limma-voom approach, excluding donors with idiopathic pulmonary fibrosis that were present in the parent dataset. The published cell type annotations were used, and analysis was restricted to the 10 cell types with a matching cell type designation in both data sets (AT1, AT2, ciliated, AEC, CAP1, CAP2, LEC, alveolar macrophages, T and NK cells). For the meta-analysis, each cohort was fitted separately in each cell type after expression filtering (genes with ≥ 5 counts in ≥ 3 donors retained). Per-cohort log_2_ fold changes and their standard errors were combined by fixed-effects inverse-variance meta-analysis for genes tested in both cohorts, and meta-P values were Benjamini-Hochberg adjusted separately for each cell type. A gene × cell-type observation was considered supported by both cohorts if the meta FDR was *<* 0.05 and the effect direction agreed between cohorts. The validation cohort was used only to test specific genes from the discovery analysis, not to filter the primary classification.

### Transcription factor regulon analysis

Gene regulatory networks were inferred using pySCENIC in the accompanying postnatal atlas, retaining motif-supported TF-targets. For each TF regulon, overlap with the prioritized genes was tested by two-sided Fisher’s exact test against a universe of all 15,801 regulon target genes. TFs with 10 or more targets in the universe were tested, with Benjamini-Hochberg correction across TFs. Per-cell regulon activity was scored with AUCell, and the median score per donor and cell type was computed for donor × cell-type combinations (minimum 20 cells per donor). Trajectories across log-scaled postnatal age were summarized with natural-spline fits (3 df). For each donor and cell type, we calculated a regulon target score as the mean log2 CPM of the regulon’s target genes minus that of expression-matched control genes with no developmental age trend. This yielded a single measure of coordinated regulon target expression that could be compared between donors. Scores were then centered on the median of healthy donors within each cohort, so that zero corresponds to typical healthy expression. COPD and healthy donors were compared by two-sided Wilcoxon rank-sum test. SOX6 expression in AT2 cells was modeled across postnatal age in the human atlas with a natural spline. Mouse Sox6 expression was obtained from pseudobulked AT2 cells in two postnatal mouse lung atlases as reported separately [14, 31, 32].

### Immunofluorescence imaging

Neonatal and adult human lung tissue were obtained and prepared as described separately [14]. The following antibodies were used for IF staining: human LAMP3 (rat, Novus cat. DDX0191P-100, 1:100), SOX6 (rabbit, Proteintech cat. 14010-1-AP, 1:100).

### Gene prioritization sensitivity analysis

To test whether the GWAS prioritized gene classification in Fig. 3b and Fig. 4b were influenced by the supervised agentic prioritization scheme, these analyses were repeated using an automated gene prioritization approach without manual curation. Each locus was assigned the FLAMES-prioritized gene where available and otherwise the gene closest to the lead variant. Intergenic loci were excluded. Detection, age-association and COPD differential-expression classification were analyzed using identical thresholds as above.

## Acknowledgments

We would like to acknowledge and thank the core facilities at Penn and CHOP without whom we could not have completed this work. Confocal microscopy was performed in the Penn Cell and Developmental Biology Microscopy Core (RRID:SCR_022373) and the CCR Optical Microscopy and Analysis Laboratory. We gratefully acknowledge All of Us participants for their contributions, without whom this research would not have been possible. We also thank the National Institutes of Health’s All of Us Research Program for making available the participant data examined in this study. We gratefully thank Million Veteran Program (MVP) staff, researchers, and volunteers, who have contributed to MVP, and especially participants who previously served their country in the military and now generously agreed to enroll in the study. (See https://www.research.va.gov/mvp/ for more details). We thank all the participants, staff, researchers, and principal investigators in each biobank or genomics initiative who made the Global Biobank Meta-analysis Initiative (GBMI) possible. We gratefully acknowledge the participants of Genes & Health for their contributions, without whom this research would not have been possible.

## Declarations

### Ethics Approval

Patient samples described in the postnatal lung atlas were collected under the protocol “Molecular and Clinical Analysis of Syndromic and Isolated Anomalies of the Foregut” that has been approved by the Institutional Review Board of the Children’s Hospital of Philadelphia (IRB protocol, 12-009788).

### Data availability

Summary statistics for within- and across-population meta-analyses are publicly available as of the date of publication in the GWAS Catalog (https://www.ebi.ac.uk/gwas/). Single-cell RNA-sequencing data from the postnatal lung atlas have been deposited at GEO as GSE324191 and are publicly available as of the date of publication.

### Code availability

Code used for the analyses described in this manuscript can be found at https://github.com/ampregnall/copd-development-gwas. Software packages and associated URLs are included as follows: LDSC 1.0.1, https://github.com/bulik/ldsc; gwaslab 3.6.3, https://github.com/Cloufield/gwaslab; MR-MEGA v0.2, https://genomics.ut.ee/en/tools; HyPrColoc 0.0.2 https://github.com/jrs95/hyprcoloc; MAGMA v1.10, https://ctg.cncr.nl/software/magma; PoPS https://github.com/FinucaneLab/pops; FLAMES, https://github.com/Marijn-Schipper/FLAMES/tree/master; ENSEMBL VEP, https://github.com/Ensembl/ensembl-vep; GenomicSEM, https://github.com/GenomicSEM/GenomicSEM; pleioh2g, https://github.com/yjzhao1004/pleioh2g; LAVA, https://github.com/josefin-werme/LAVA; Popcorn, https://github.com/brielin/popcorn.

### Declaration of AI use

The authors used large language model-based coding assistants to write and debug analysis code. All analysis code was reviewed and run by the authors. No figures or images were generated by large language model systems. Additionally, the authors used an LLM-based assistant (Claude Opus 5.5; Anthropic, San Francisco, CA) to review the manuscript and supplementary data before submission, checking internal consistency between the text, figures and supplementary tables, numerical reproducibility and adherence to journal style. The authors take full responsibility for the content and accuracy of this manuscript.

### Author contributions

AMP: conception and design of the study; analysis and interpretation of data; generation of code and visualization; manuscript preparation. JDP: conception and design of the study; analysis and interpretation of data; generation of code and visualization; manuscript preparation. MPM: analysis and interpretation of data; generation of code and visualization, manuscript preparation. JT: analysis and interpretation of data; generation of code and visualization. SY: analysis and interpretation of data; generation of code and visualization. WJ: analysis and interpretation of data; generation of code and visualization. SPR: analysis and interpretation of data; generation of code and visualization. IC: acquisition, analysis, and interpretation of data. ARP: acquisition, analysis, and interpretation of data. JK: conception and design of the study. EEM: conception and design of the study. DBF: conception and design of the study. sample acquisition. MGL: conception and design of the study; acquisition, analysis, and interpretation of data; manuscript preparation. BFV: conception and design of the study; acquisition, analysis, and interpretation of data; manuscript preparation. MCB: conception and design of the study; acquisition, analysis, and interpretation of data; manuscript preparation. SMD: conception and design of the study; acquisition, analysis, and interpretation of data; manuscript preparation

