## Supplement Data for "A multi-population GWAS resolves the temporal, cellular, and trait-specific architecture of COPD risk"

### Description of Supplementary Information

1. **Supplementary Table 1.** Quality control statistics for summary statistics contributing to the genome-wide association study meta-analysis of clinically diagnosed chronic obstructive pulmonary disease.
2. **Supplementary Table 2.** Heritability and $\lambda_{GC}$ estimates for the multi-population and population-specific meta-analyses of clinically diagnosed chronic obstructive pulmonary disease.
3. **Supplementary Table 3.** Independent loci called via the tiling algorithm in the multi-population meta-analysis with reasons for locus merging.
4. **Supplementary Table 4.** 99% credible sets generated using approximate Bayes factor finemapping. Credible sets were annotated using Ensembl VEP to identify the most severe transcript consequence.
5. **Supplementary Table 5.** Trans-population genetic impact and genetic effect estimates from Popcorn.
6. **Supplementary Table 6.** Lead variants identified with meta-regression implemented in MR-MEGA.
7. **Supplementary Table 7.** Results of univariate testing for COPD, $FEV_1$/FVC ratio, and lifetime smoking index from Local Analysis of (co)Variant Association
8. **Supplementary Table 8.** Results of bivariate testing between COPD and either $FEV_1$/FVC ratio or lifetime smoking index from Local Analysis of (co)Variant Association
9. **Supplementary Table 9.** Multi-trait locus boundaries of COPD, $FEV_1$, FVC, $FEV_1$/FVC, PEF, and LSI called via the tiling algorithm and used for multi-trait colocalization analysis
10. **Supplementary Table 10.** Results of Bayesian multi-trait colocalization analysis between COPD, $FEV_1$, FVC, $FEV_1$/FVC ratio, PEF, and lifetime smoking index
11. **Supplementary Table 11.** Prioritized genes identified via FLAMES and the agentic-based literature review approach.
12. **Supplementary Table 12.** Differential expression of COPD prioritized genes by disease status and developmental time
13. **Supplementary Table 13.** Over representation analysis for GWAS prioritized genes in pySCENIC regulons identified in developmental atlas

### Extended Data

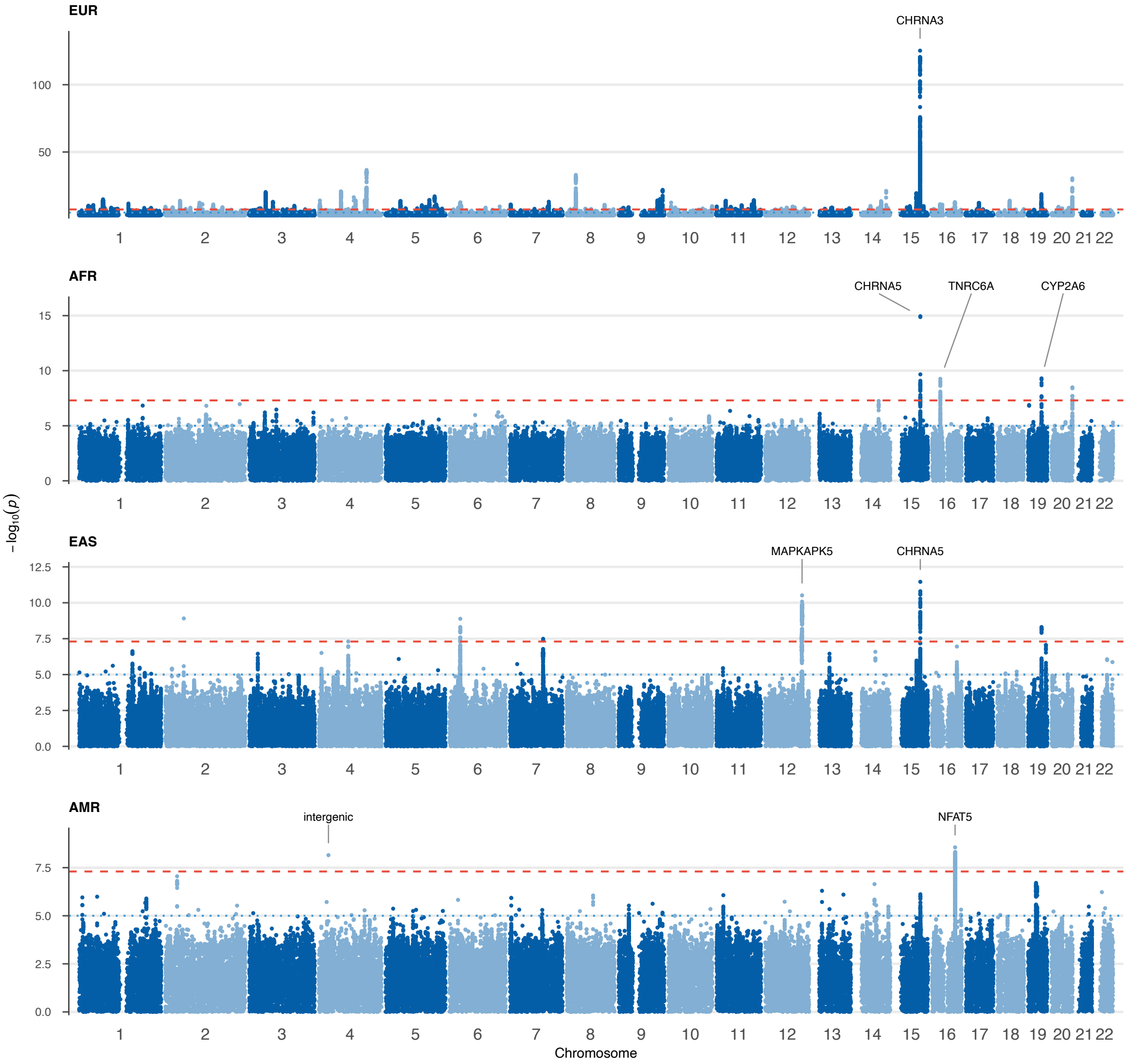



**Extended Data Fig. 1 Population-specific association plots.** Each association plot shows the results of within-population meta-analyses for individuals most similar to the 1000 Genomes European (EUR), African (AFR), East Asian (EAS), and Admixed American (AMR) super-populations. CSA is not shown as there were no genome-wide significant loci. The x-axis reports the chromosomal position of each single nucleotide polymorphism while the y-axis reports the strength of association reported as $-log_{10}(p)$. The dashed red line delineates the genome-wide significance threshold ($P < 5 \times 10^{-8}$) while the dashed blue line delineates a suggestive significance threshold ($P < 1 \times 10^{-5}$)

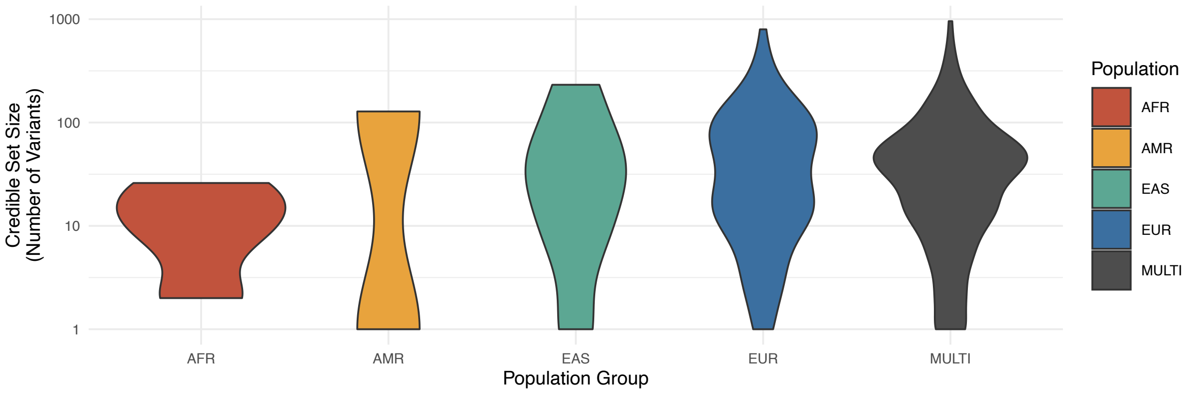


**Extended Data Fig. 2 Distribution of 99% credible set sizes by population group.** Each violin shows the number of variants per 99% credible set from approximate Bayes factor statistical fine-mapping applied to the population-specific GWAS meta-analyses and the multi-population GWAS meta-analysis. CSA is not shown as there were no genome-wide significant loci.

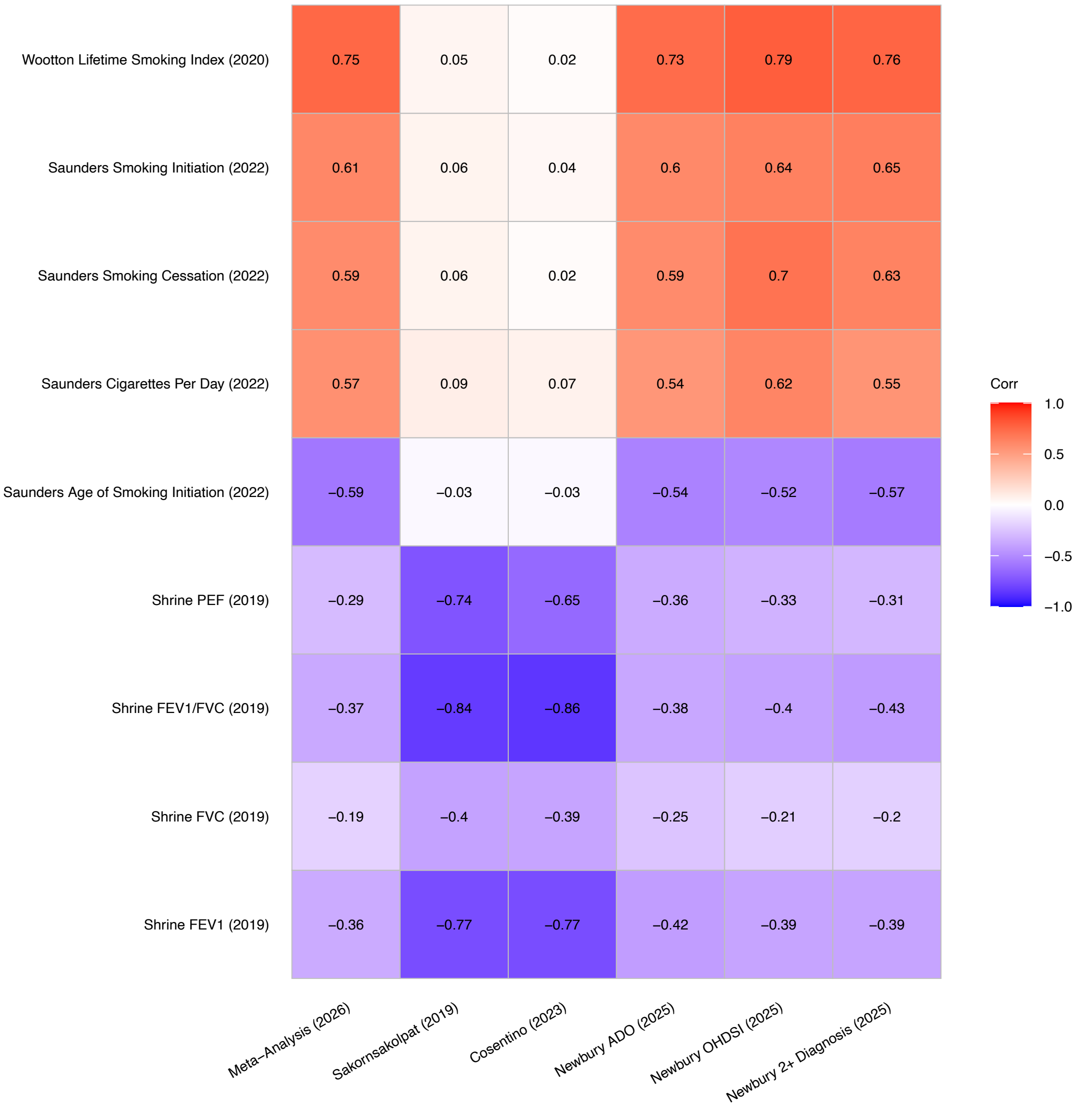



**Extended Data Fig. 3 Cross-trait global genetic correlations.** Heatmap demonstrating global genetic correlations between GWAS of different COPD traits including the current meta-analysis of clinically diagnosed COPD, spirometrically defined COPD (Sakornsakolpat), a machine-learning predicted probability of COPD based on spirometric waveforms (Cosentino), and clinically diagnosed COPD using different EHR-phenotyping algorithms (Newbury) and GWAS of spirometric lung function and smoking traits.

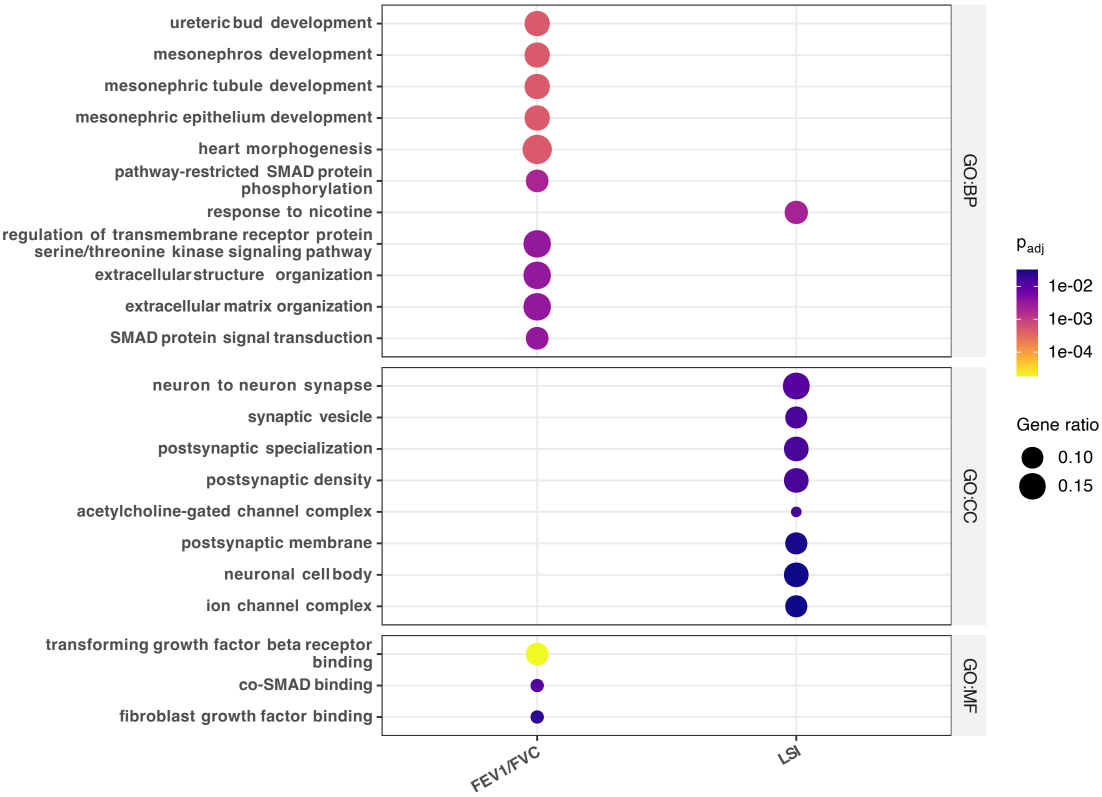


**Extended Data Fig. 4 Biological processes enriched at sites with common genetic architecture between COPD and $FEV_1$/FVC or smoking**. Over-representation analysis of protein-coding genes located nearest loci where (1) a significant proportion of SNP-based heritability was shared between COPD and $FEV_1$/FVC or lifetime smoking index or (2) multi-trait colocalization analysis identified shared causal genetic architecture between the respective traits. Over-representation analysis was performed on GO Biological Processes, GO Cellular Components, and GO Molecular Function gene families.

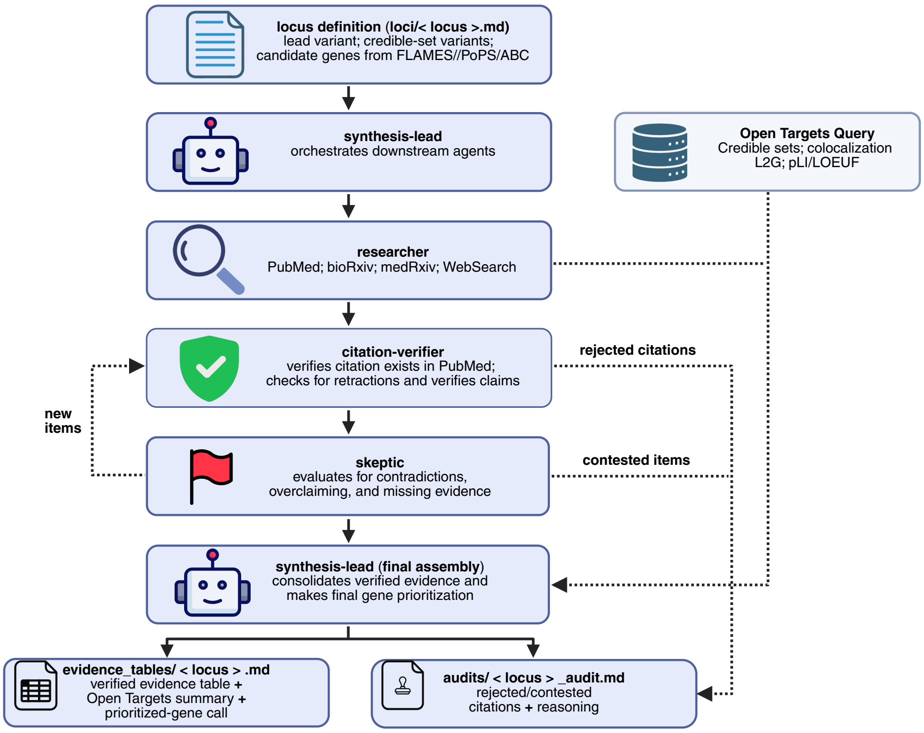



**Extended Data Fig. 5 Multi-agent literature review and evidence synthesis for GWAS locus gene prioritization** Flowchart outlining the agentic gene prioritization approach

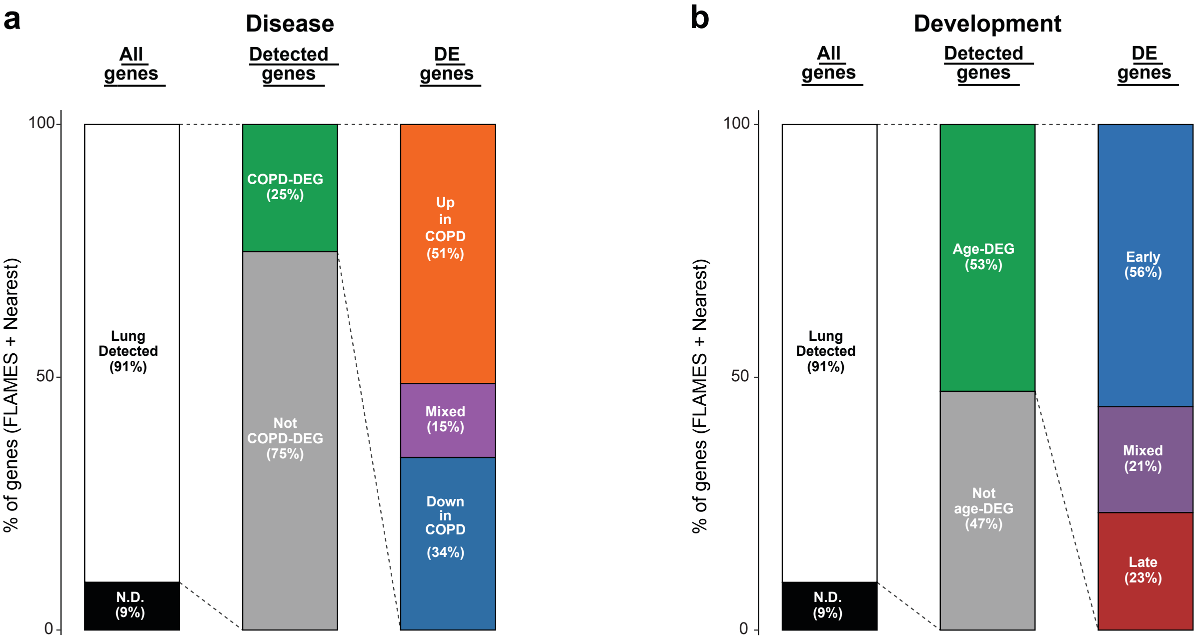



**Extended Data Fig. 6 Proportion of GWAS prioritized genes sensitivity analysis that are differentially expressed in (a) disease or (b) development** Barcharts outlining the proportion of genes prioritized using the FLAMES plus nearest gene approach that are detected in lung, differentially expressed between samples from patients with COPD and healthy donors or that demonstrate age-associated expression patterns.

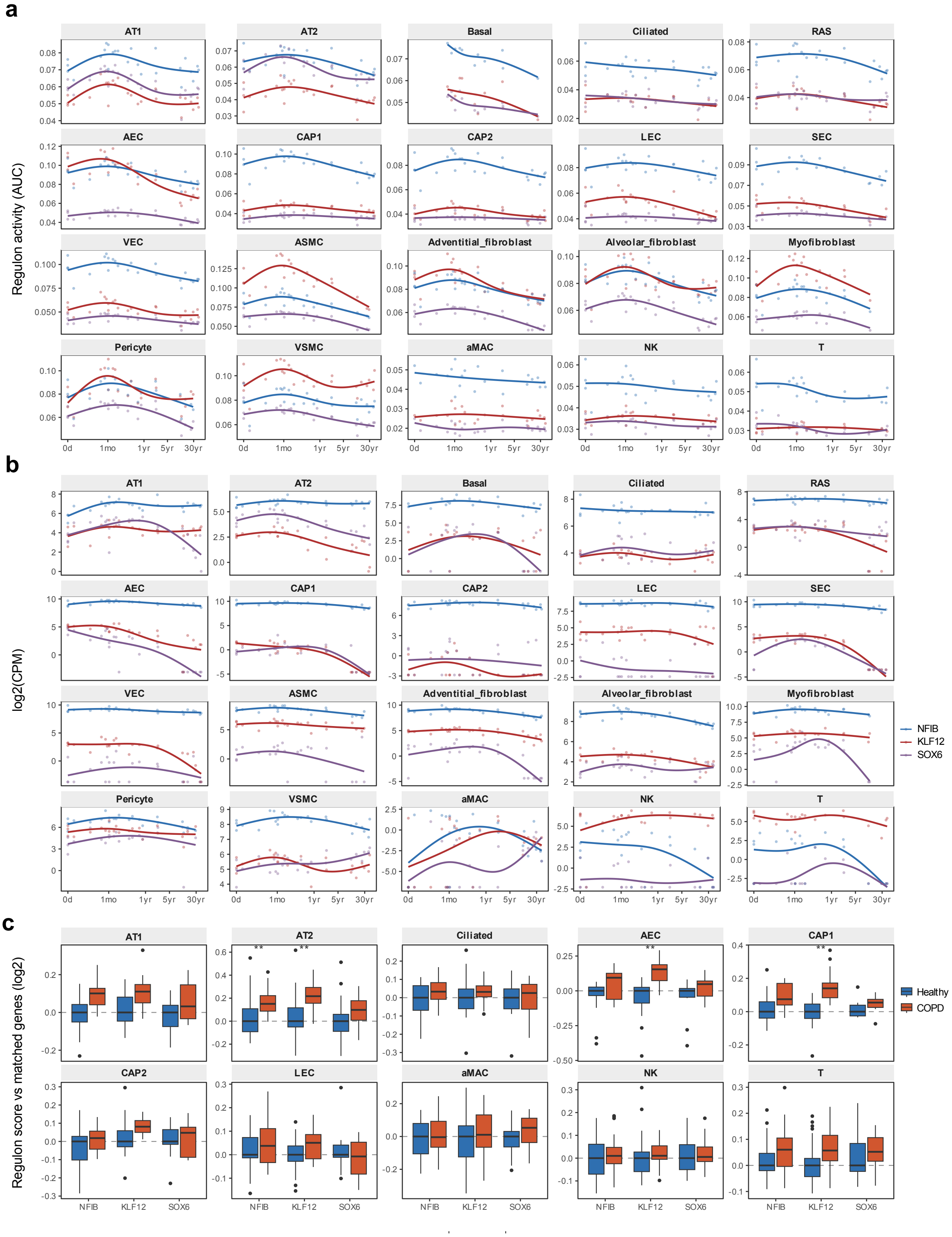


**Extended Data Fig. 7 Developmental decline and COPD reactivation of the NFIB, KLF12 and SOX6 regulons across all tested cell types.** (**a**) Regulon activity across postnatal age in different cell types. Each point represents one donor AUCell value. Lines are natural-spline fits (3 df) computed separately for each cell type $\times$ transcription factor. (**b**) Expression of the same three transcription factors over age. Layout, age axis and spline fits as in (a). (**c**) Regulon target score in healthy and COPD donors for the 10 cell types testable in both adult cohorts (Penn: $n = 9$ healthy, 7 COPD; Kaminski: $n = 28$ healthy, 17 COPD). Boxes show the median and interquartile range, whiskers extend to $1.5 \times$ IQR and points beyond are plotted individually. P values are two-sided Wilcoxon rank-sum tests on the pooled donors of both cohorts, BH-adjusted across all 30 transcription factor $\times$ cell-type tests shown (** P.adj $< 0.01$, * P.adj $< 0.05$).
